# Marital Status and Cognitive–Functional Trajectories in Cognitively Normal and Mild Cognitively Impaired Older Adults

**DOI:** 10.64898/2026.12.06.26369795

**Authors:** Malcolm Taong, Wei Xing Toh

## Abstract

**INTRODUCTION:** We investigated cross-sectionally and longitudinally, whether marital status differences in cognitive and functional outcomes and their association differs among cognitively normal (CN) individuals and those with mild cognitive impairment (MCI).

**METHODS:** Participants were 10015 individuals aged ≥50 years from the National Alzheimer’s Coordinating Center (NACC) cohort. Linear mixed-effects models examined associations of marital status and clinical status with Functional Activities Questionnaire (FAQ) and cognitive scores.

**RESULTS:** Married participants had the highest baseline cognitive scores. Among MCI participants, married individuals had the highest baseline FAQ scores and the worst cognitive and functional trajectories. Trajectories of CN participants did not differ by marital status. The negative association between FAQ and cognition was stronger in MCI than CN participants, particularly among married individuals.

**DISCUSSION:** Marriage was not uniformly associated with better outcomes. These findings highlight the importance of considering marital status and clinical stage when interpreting cognitive and functional scores in memory clinic samples.

## 1. BACKGROUND

Early identification of cognitive decline is essential for timely treatment, support planning, and intervention^1^. Social relationships may shape how cognitive concerns are discussed and brought to clinical attention, while also contributing more broadly to cognitive health in later life^2^. Among social relationships, late-life marital status has long been recognised as an important social determinant of health^3^. Late-life marital histories are increasingly diverse, with rising rates of divorce, widowhood, and lifelong singlehood among older adults^4,5^. Literature predominantly show being married is associated with better cognitive functioning in older adults^6^, with married individuals experiencing slower cognitive decline compared to their unmarried counterparts^7^, as marriage provides emotional and practical support that may enhance cognitive reserve and delay cognitive impairment^8^. Yet, recent findings suggest that marriage may not always be protective, with unmarried individuals found to have lower dementia risk compared to married ones^9^. Given that dementia is characterized by impairments in cognition and everyday functioning^10^, these highlight the need to better understand the interplay between marital status and cognition, and everyday functioning across clinical stages.

Married older adults tend to engage in more routine health screening than their unmarried counterparts, due to spousal influences that enhance health awareness and the proactive use of healthcare services^11^. An important component of cognitive screening, functional impairment in instrumental activities of daily living (IADL) is a common informant-reported indicator of decline^12,13^. Informant ratings of cognition and everyday functioning are associated with objective cognitive and IADL performance, and frequently align more closely than self-reports^14–17^. Nevertheless, a growing body of work shows that the utility of informant-dependent measures varies with the participant’s broader social context, including informant type and contact frequency^17–20^. Existing work, however, has largely focused on characteristics of individual informants, rather than participants’ broader relational context. Marital status may be particularly relevant as it is associated with differences in quantity and type of social relationships in later life^21^, which may influence informants’ opportunities to observe and report functional difficulties. These differences may be particularly consequential at different clinical stages as functional difficulties may become more apparent with increasing cognitive impairment^22^. However, few studies have examined marital status differences in cognitive and functional trajectories, and existing work rarely stratifies these associations by clinical stage at enrolment.

The associations involving marital status with cognitive and functional outcomes may also differ across clinical stages. Cognitive function is closely associated with IADL across the clinical continuum^23^, although the strength of this association varies by clinical status^10^. Specifically, associations may be weaker in cognitively normal (CN) participants due to preserved cognition and subtle functional changes^24,25^, but stronger at mild cognitive impairment (MCI) as difficulties in performing IADL become more observable with declining cognition^26,27^. Marital status may further shape these patterns. Married individuals typically report more close social ties^28,29^, which may increase the number of people who can observe changes in everyday functioning and facilitate its reporting. This advantage may be most apparent at MCI, when difficulties are emerging but still inconsistent and therefore more likely to be noticed by a larger network. Married participants’ functional reports may thus be more strongly associated with their objective cognition than those of unmarried participants. In CN participants, functional and cognitive changes are subtle and marital differences in this association may be minimal.

First, we examined whether marital status was associated with baseline levels and longitudinal change in cognition and functional dependence, and whether these associations differed between CN participants and those with MCI. We hypothesised that married and CN participants would have better baseline cognitive performance, lower baseline functional dependence, and less cognitive and functional decline over time. As a secondary exploratory analysis, we tested whether the association between cognition and functional dependence varied by marital status and clinical group, and whether these patterns changed over time. We expected poorer cognitive performance to be associated with greater functional dependence, and the negative association to be stronger in married participants and those with MCI.

## 2. METHODS

### 2.1. Participants

This study used data from the National Alzheimer’s Coordinating Center (NACC), an ongoing longitudinal study in the United States that records the cumulative enrolment of NIA-funded Alzheimer’s Disease Research Centres (ADRCs). The NACC Uniform Data Set (UDS) provides longitudinal clinical data on AD and related dementias^30^. Since its inception in 2005, the UDS has been collected typically within a ± 6-month timeframe, following a standardised assessment protocol administered by qualified clinicians or research staff^31^. Information was obtained through direct evaluations or observations of participants and recorded on UDS assessment forms at the time of data collection. The analyses used the NACC data freeze of December 2025 and version 3 of the UDS^32^.

Participants who were at least 50 years old at enrolment and had at least one follow-up visit were included. At baseline, participants reported their marital status as married, widowed, divorced, separated, living as married or a domestic partner, or never-married. Due to the small sample sizes in some categories, individuals living as married or in domestic partnerships were combined with the married category, and those who were separated were grouped with the divorced category^9^. Participants who were diagnosed with dementia at enrolment and had incomplete measures used in the analyses were excluded. Ethics approval and informed consent were obtained locally by each participating ADRC. The key demographics are summarised in Table 1.

**Table 1.** Stratified Demographics.

|  | Cognitively Normal<br>(*n* = 5803) | Mild Cognitive Impairment<br>(*n* = 4212) |
|---|---|---|
| Age (*M*, SD) | 69.7 (7.84) | 71.2 (8.14) |
| Years of education (*M*, SD) | 16.4 (2.55) | 16.1 (2.82) |
| Sex |  |  |
| Male (*n*, %) | 2017 (34.8) | 2102 (49.9) |
| Marital Status |  |  |
| Married (*n*, %) | 3713 (64.0) | 3113 (73.9) |
| Divorced (*n*, %) | 1008 (17.4) | 525 (12.5) |
| Widowed (*n*, %) | 659 (11.4) | 371 (8.8) |
| Never-married (*n*, %) | 423 (7.3) | 203 (4.8) |
| Follow-Up Duration (*M*, SD) | 3.42 (2.55) | 2.38 (2.16) |
| Number of Visits (*M*, SD) | 3.23 (1.67) | 2.69 (1.47) |

### 2.2. Measures

#### 2.2.1 Neuropsychological Test Battery

Participants completed version 3 of the NACC UDS neuropsychological battery at each visit^33^. A general cognitive composite score for each visit was calculated by averaging standardised scores across 9 neuropsychological tests spanning multiple cognitive domains^34^, including the Trail Making tests A and B, forward and backward Digit Span, Animals and Vegetables verbal fluency, letter-cued phonemic verbal fluency, Multilingual Naming Test, Benson Complex Figure Test, and Craft Story 21 Test. Higher cognitive composite scores indicated better cognitive performance.

#### 2.2.2 Clinical Dementia Rating

The Clinical Dementia Rating (CDR) scale is a clinician-administered, semi-structured interview designed to evaluate functioning across 6 areas: memory, orientation, judgment and problem solving, community activities, home and hobbies, and personal care^35^. It has been developed as a standardised tool to stage dementia severity. Each of the domains was rated on a 5-point scale (0, 0.5, 1, 2, 3), with higher scores reflecting more severe impairment. In the present study, participants were classified as being cognitively normal (CN, *n* = 5803) or as having mild cognitive impairment (MCI, *n* = 4212) based on CDR® Dementia Staging Instrument global scores of 0 and 0.5, respectively, at enrolment.

#### 2.2.3 Functional Activities Questionnaire

The Functional Activities Questionnaire (FAQ) is a 10-item clinician-administered measure to evaluate participants’ functional dependence in IADL^36^. Participants were rated on their difficulty in completing daily activities such as travelling and paying attention over the past 4 weeks from a study partner interview. Each activity was rated on a 4-point scale (0 = Normal; 1 = Has difficulty, but does by self; 2 = Requires assistance; 3 = Dependent; 8 = Not applicable [e.g., never did]; 9 = Unknown). Participants rated 8 or 9 were recoded as 0, and ratings were summed, with higher FAQ scores indicating greater functional difficulty^37^. Prior work indicate the FAQ has strong validity with cognition, is most sensitive to mild functional difficulty, and discriminates reasonably well between normal ageing, MCI and dementia^38^.

#### 2.3. Statistical analysis

Longitudinal trajectories of cognition and FAQ scores were examined using linear mixed-effects models (LMMs), fitted separately for each outcome. Time was modelled as a continuous variable representing years since enrolment, with Time = 0 corresponding to baseline. Fixed effects included time, marital status, clinical group, all two-way interactions among these variables, and their three-way interaction. This specification allowed baseline differences and linear rates of change associated with marital status to vary across clinical groups. All models included participant-level random intercepts and random slopes for time. Models were adjusted for participant sex, years of education and age. Each covariate was entered together with its interaction with time, allowing rates of change to vary by covariate. Models were built hierarchically. Model 1 included the main effects of time, marital status, clinical group, and covariates. Model 2 added the interaction of each predictor with time. Model 3 added the interaction of marital status and clinical group, and marital status, clinical group and time which tested whether differences between marital groups in baseline level and rate of change differed between CN and MCI participants. Baseline comparisons were calculated using estimated marginal means evaluated at Time = 0, and comparisons of rates of change were calculated using estimated time slopes. Dunnett-type multiplicity adjustments were applied separately to the three marital status comparisons within each clinical group. Lastly, to explore whether the association between cognition and functional dependence differed by marital status and clinical group, FAQ scores were modelled as a function of cognitive scores in an LMM using the random-effects structure described above. All analyses were conducted using R version 4.4.2.

## 3. RESULTS

### 3.1 Cognition

Likelihood ratio tests indicated that Model 2, which incorporated time interactions, provided a significantly better fit than the main-effects model, χ²(7) =1008.39, *P* <.001. Adding the marital status × clinical group interactions in Model 3 further improved model fit, χ²(6) = 46.13, *P* < .001 (Supplemental Material; Table 1). These findings support the inclusion of time-dependent effects and marital status × clinical group interactions when examining cognitive scores, suggesting that associations between marital status, clinical group, and cognition may vary over time and across clinical groups. Results are therefore reported from the full model (Model 3). At baseline, CN participants enrolled with higher cognitive scores than participants with MCI (*b* = 0.511, SE = 0.013, *P* < .001). Over time, participants showed a small decrease in cognition (*b* = −0.0061, SE = 0.0013, *P* < .001), and this decline was steeper for participants with MCI than CN participants (*b* = −0.045, SE = 0.0035, *P* < .001).

Baseline cognitive scores differed by marital status, *F*(3, 16843.6) = 5.78, *P* < .001; partial η² = 0.001, and this difference did not vary significantly by clinical group (Marital Status × Clinical Group: *F*(3, 16754.4) = 2.30, *P* = .075; partial η² < 0.001). Averaged across clinical groups, married participants enrolled with higher cognitive scores than widowed (*b* = 0.032, SE = 0.012, *P* = .009), divorced (*b* = 0.029, SE = 0.011, *P* = .009), and never-married participants (*b* = 0.054, SE = 0.019, *P* = .004).

In contrast, rates of cognitive change differed by marital status (Marital Status × Time: *F*(3, 7308.7) = 13.18, *P* < .001; partial η² = 0.005), and these differences varied by clinical group (Marital Status × Clinical Group × Time: *F*(3, 7135.5) = 9.74, *P* < .001; partial η² = 0.004). Averaged across clinical groups, married participants showed a greater decrease in cognition over time than divorced (*b* = −0.013, *SE* = 0.003, *P* = .001), never-married (*b* = −0.018, *SE* = 0.005, *P* = .002), and widowed participants (*b* = −0.016, *SE* = 0.003, *P* < .001). Among CN participants, rates of change did not differ between married and unmarried groups (all *P* > .38). Among participants with MCI, widowed (*b* = −0.027, SE = 0.0056, *P* < .001), divorced (*b* = −0.024, SE = 0.0052, *P* < .001), and never-married participants (*b* = −0.036, SE = 0.009, *P* = .002) showed less cognitive decline than married participants. Table 2 in the Supplementary Materials show the adjusted baseline cognitive scores and rates of change by clinical group and marital status.

**Table 2.** Association of Cognition on FAQ Scores by Clinical Group and Marital Status.

| Group | Association at baseline, estimate (95% CI)<sup>a</sup> | *P* value<sup>c</sup> | Association over time, estimate (95% CI)<sup>b</sup> | *P* value<sup>c</sup> |
|---|---|---|---|---|
| All participants | −1.20 [−1.34, −1.05] | <.001 | −0.40 [−0.46, −0.35] | <.001 |
| Married | −1.69 [−1.80, −1.57] | <.001 | −0.46 [−0.50, −0.42] | <.001 |
| Widowed | −1.12 [−1.50, −0.93] | <.001 | −0.54 [−0.63, −0.45] | <.001 |
| Divorced | −1.12 [−1.37, −0.87] | <.001 | −0.37 [−0.46, −0.29] | <.001 |
| Never-married | −0.771 [−1.17, −0.37] | .002 | −0.24 [−0.40, −0.07] | .005 |
| Cognitively normal |  |  |  |  |
| Overall<sup>d</sup> | −0.29 [−0.47, −0.10] | .002 | −0.20 [−0.26, −0.14] | <.001 |
| *Marital status* |  |  |  |  |
| Married | −0.39 [−0.56, −0.21] | <.001 | −0.26 [−0.31, −0.21] | <.001 |
| Widowed | −0.29 [−0.65, 0.06] | .11 | −0.23 [−0.33, −0.134] | <.001 |
| Divorced | −0.31 [−0.62, 0.01] | .06 | −0.179 [−0.27, −0.088] | <.001 |
| Never-married | −0.17 [−0.67, 0.33] | .51 | −0.13 [−0.30, 0.044] | 0.14 |
| Mild cognitive impairment |  |  |  |  |
| Overall<sup>d</sup> | −2.11 [−2.33, −1.89] | <.001 | −0.60 [−0.69, −0.51] | <.001 |
| *Marital status* |  |  |  |  |
| Married | −2.99 [−3.14, −2.84] | <.001 | −0.66 [−0.71, −0.60] | <.001 |
| Widowed | −2.14 [−2.58, −1.70] | <.001 | −0.85 [−1.01, −0.70] | <.001 |
| Divorced | −1.94 [−2.31, −1.55] | <.001 | −0.57 [−0.71, −0.42] | <.001 |
| Never-married | −1.37 [−2.00, −0.75] | <.001 | −0.34 [−0.62, −0.062] | 0.017 |

NOTE. Estimates represent the difference in FAQ score per 1-unit increase in cognitive composite score; negative values indicate that greater cognition was associated with less functional dependence. The model included participant-level random intercepts and random slopes for time; *df* were approximated using the Satterthwaite method.
<sup>a</sup>Cognition–FAQ association at baseline (Time = 0).
<sup>b</sup>Rate of change in the cognition–FAQ association; negative values indicate that the negative association became stronger over follow-up.
<sup>c</sup>Test of whether the estimate differs from 0.
<sup>d</sup>Averaged with equal weight across the 4 marital status categories.

### 3.2 Functional Dependence

Likewise, likelihood ratio tests indicated that Model 2, which incorporated time interactions, provided a significantly better fit than the main-effects model, χ²(7) =1280.98, *P* <.001. Adding the marital status × clinical group interactions in Model 3 further improved model fit, χ²(6) = 148.56, *P* < .001 (Supplemental Material; Table 3). Results are therefore reported from the full model (Model 3). At baseline, CN participants enrolled with lower FAQ scores than participants with MCI (*b* = −2.97, SE = 0.089, *P* < .001). Over time, participants showed an overall increase in FAQ scores (*b* = 0.39, SE = 0.015, *P* < .001), and this increase was steeper for participants with MCI than CN participants (*b* = 0.79, SE = 0.041, *P* < .001).

Baseline FAQ scores differed by marital status (*F*(3, 12332.7) = 26.57, *P* < .001; partial η² = 0.006). Averaged across clinical groups, married participants enrolled with higher FAQ scores than divorced (*b* = 0.63, SE = 0.08, *P* < .001) and never-married participants (*b* = 0.68, SE = 0.13, *P* < .001), but not widowed participants (*b* = 0.16, SE = 0.09, *P* = .095). Rates of change in FAQ scores also differed by marital status (Marital Status × Time: *F*(3, 8951.8) = 15.62, *P* < .001; partial η² = 0.005). Averaged across clinical groups, married participants showed a greater increase in FAQ scores over time than divorced (*b* = 0.17, *SE* = 0.035, *P* < .001) and never-married participants (*b* = 0.32, *SE* = 0.06, *P* < .001), but not widowed participants (*b* = 0.069, *SE* = 0.035, *P* = .13).

Marital status differences in both baseline FAQ scores (Marital Status × Clinical Group: *F*(3, 12276.5) = 32.06, *P* < .001; partial η² = 0.008) and rates of change (Marital Status × Clinical Group × Time: *F*(3, 8697.6) = 14.21, *P* < .001; partial η² = 0.005) varied by clinical group. Among CN participants, FAQ scores did not differ between married and unmarried groups at enrolment (all *P* > .84) or in their rate of change (all *P* > .36). Among participants with MCI, married participants enrolled with higher FAQ scores than widowed (*b* = 0.39, SE = 0.15, *P* = .025), divorced (*b* = 1.30, SE = 0.21, *P* < .001), and never-married participants (*b* = 1.40, SE = 0.21, *P* < .001). Married MCI participants also showed a greater increase in FAQ scores over time than divorced (*b* = 0.33, *SE* = 0.058, *P* < .001) and never-married participants (*b* = 0.62, *SE* = 0.11, *P* < .001), but not widowed participants (*b* = 0.086, *SE* = 0.059, *P* = .37). Table 4 in the Supplementary Materials show the adjusted baseline FAQ scores and rates of change by clinical group and marital status. Figure 1 presents the estimated longitudinal trajectories for cognitive and FAQ scores across marital and clinical groups.

**Figure 1.**
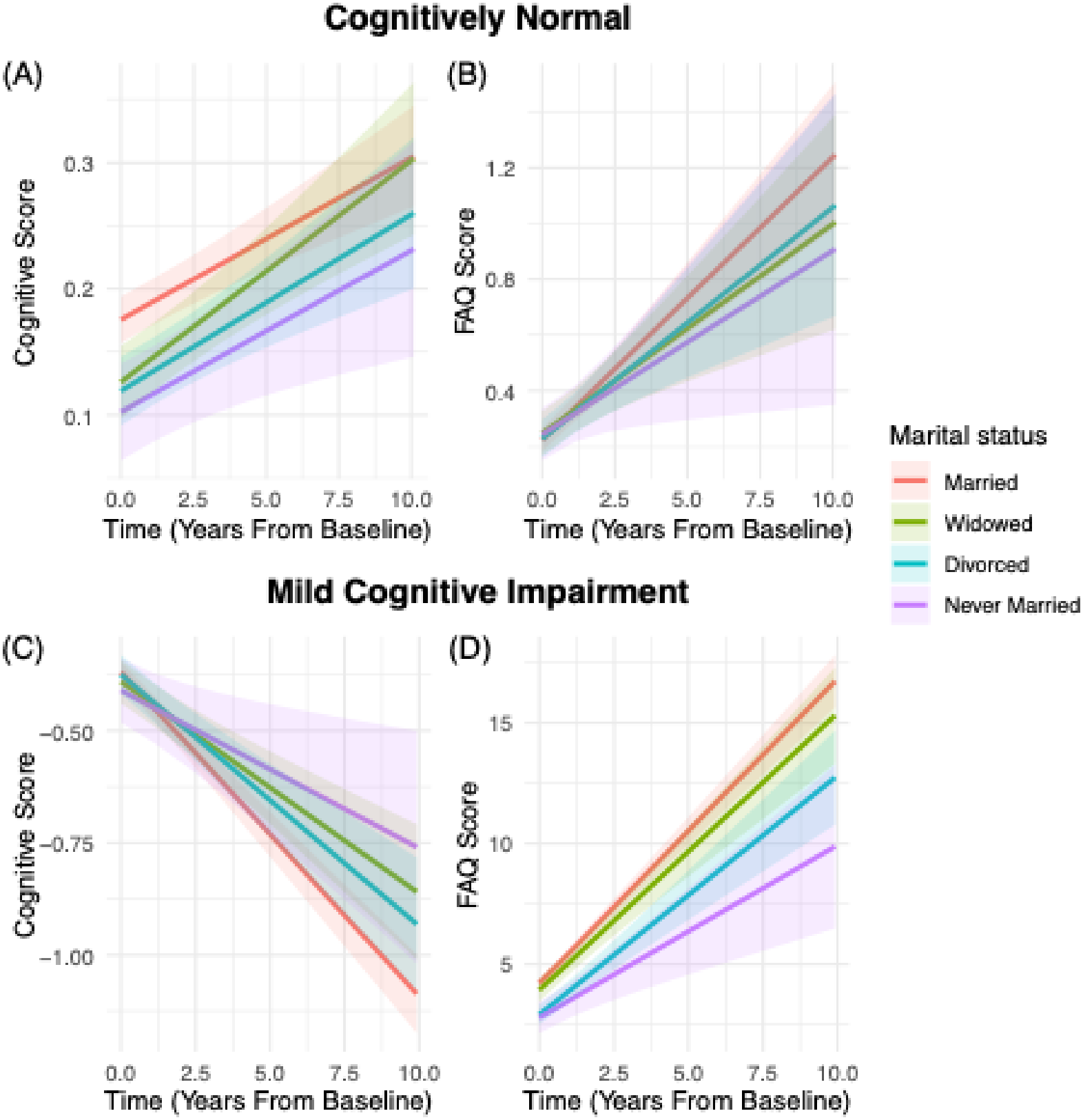
Trajectories of FAQ and Cognitive Scores over Time across Marital Groups and Clinical Status. NOTE. For CN participants, **(A)** cognitive and **(B)** FAQ trajectories. For MCI participants, **(C)** cognitive and **(D)** FAQ trajectories.

### 3.3. Relationships between FAQ and Cognitive Scores

As a secondary exploratory analysis, we examined whether the association between cognition and FAQ scores varied by marital status and clinical group and if these associations changed over time. At baseline, averaged across clinical and marital groups, higher cognition was associated with lower FAQ scores (*b* = −1.23, *SE* = 0.052, *P* < .001), and this negative association was stronger in MCI than in CN participants (*b* = −2.28, *SE* = 0.097, *P* < .001). As seen in Figure 2, marital differences in the baseline association varied by clinical group (Marital Status × Cognition × Clinical Group: *F*(3, 15660.6) = 8.09, *P* < .001; partial η² = 0.002). Among CN participants, the association did not differ between married and unmarried groups (all *P* > .80). Among participants with MCI, the negative association was stronger in married participants than in widowed (*b* = −0.85, *SE* = 0.24, *P* = .001), divorced (*b* = −1.05, *SE* = 0.21, *P* < .001), and never-married participants (*b* = −1.61, *SE* = 0.33, *P* < .001).

**Figure 2.**
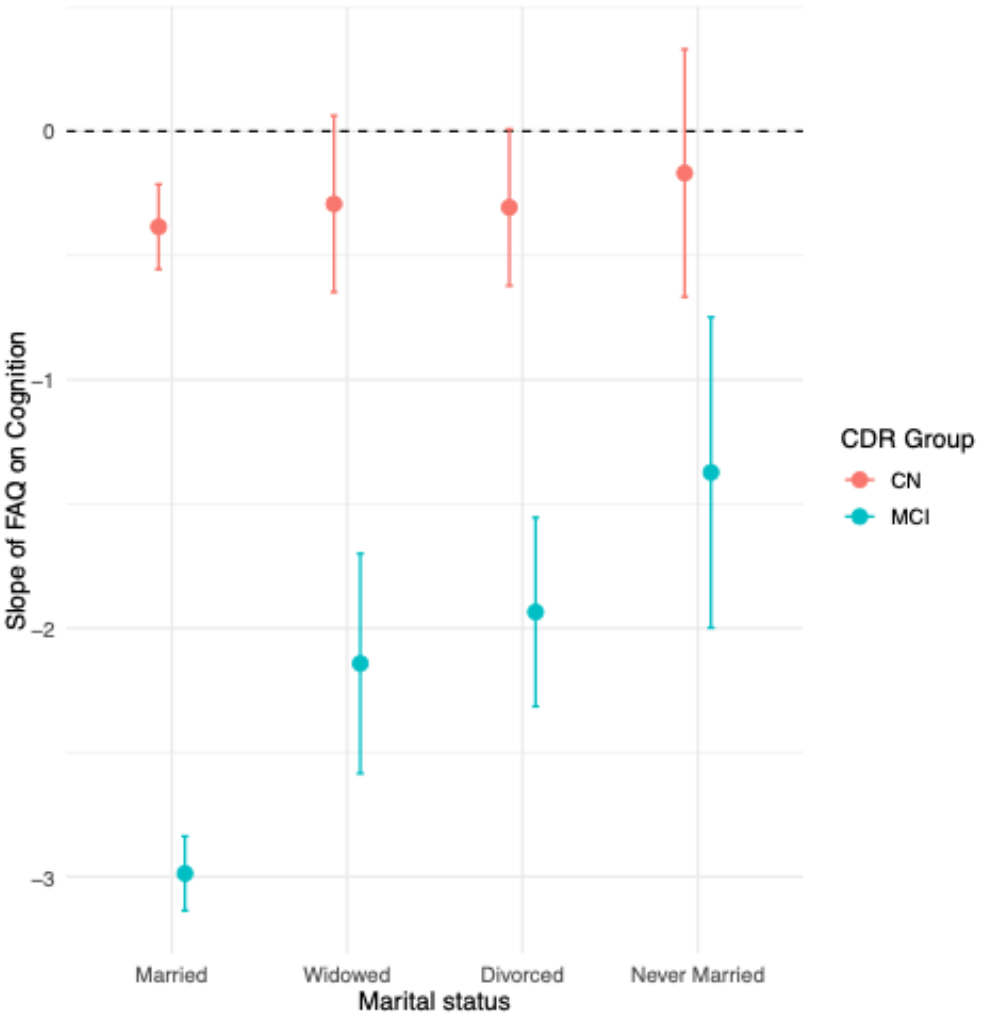
Association between FAQ and Cognitive Scores across CDR and Marital Groups. NOTE. For CN participants, the association between FAQ and cognitive scores did not differ significantly by marital status. For MCI participants, married participants exhibited the strongest negative association between FAQ and cognitive scores.

To examine if marital status is associated with differences in FAQ scores for the same given level of cognition at baseline, we examined the same interaction by comparing marital status differences in FAQ across levels of cognition. As seen in Figure 3, at baseline, FAQ scores did not differ between married and unmarried groups at any level of cognition among CN participants (all *P* > .66). Meanwhile, for participants with MCI, at low cognition (−1 SD of cognitive scores), married participants had higher FAQ scores than widowed (*b* = −0.83, SE = 0.15, *P* < .001), divorced (*b* = −1.74, SE = 0.14, *P* < .001), and never-married participants (*b* = −2.04, SE = 0.22, *P* < .001). Meanwhile, at high cognition (+1 SD of cognitive scores), only divorced participants remained having lower FAQ scores than married participants (*b* = −0.51, SE = 0.21, *P* = .047).

**Figure 3.**
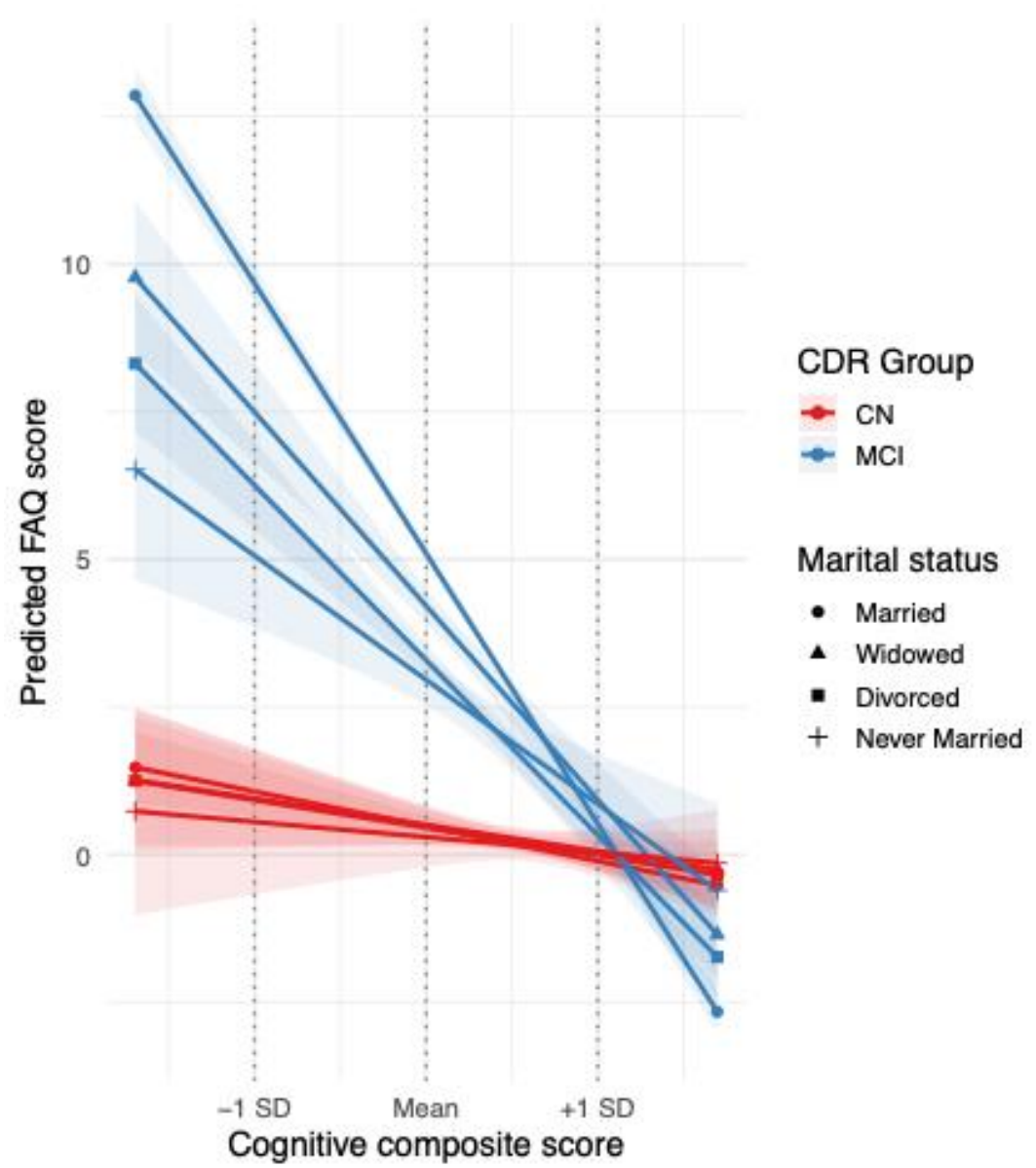
Predicted Functional Activities Questionnaire (FAQ) Scores as a Function of Cognitive Composite Scores, Clinical Group, and Marital Status at Baseline. NOTE. Model-estimated FAQ scores across the observed range of cognition for CN (red) and MCI (blue) participants, with separate lines and symbols for married, widowed, divorced, and never-married groups and shaded 95% confidence bands.

As seen in Table 2, over time, the association between cognition and FAQ scores became more negative (*b* = −0.40, SE = 0.028, *P* < .001), more so in participants with MCI than in CN participants (*b* = −0.40, SE = 0.054, *P* < .001). The rate of this change differed by marital status (Time × Marital Status × Cognition: *F*(3, 9372.4) = 4.79, *P* = .002; partial η² = 0.002), but these marital differences did not vary significantly by clinical group (Time × Marital Status × Cognition × Clinical Group: *F*(3, 9367.1) = 2.46, *P* = .061; partial η² = 0.001). Averaged across clinical groups, the association was less negative in never-married participants than in married participants (*b* = −0.22, SE = 0.086, *P* = .025), whereas divorced (*b* = −0.087, SE = 0.048, *P* = .19), and widowed participants did not differ from married participants (*b* = 0.082, SE = 0.049, *P* = .25).

## 4. DISCUSSION

Our results showed that cognition and functional dependence, and their association differed across clinical and marital groups. Across clinical groups, while married participants enrolled with the highest cognitive scores, they exhibited the greatest cognitive decline over time, contradicting literature on the protective effects of marriage on cognition^6,7^. Follow-up analyses show that marital status differences for baseline functional dependence and longitudinal cognitive and functional trajectories were concentrated in MCI rather than in CN participants. As expected, CN participants enrolled with lower FAQ scores and higher cognition than MCI participants. MCI participants also exhibited greater increase in FAQ and greater decline in cognition over time than CN participants.

In our CN sample, cognition and FAQ trajectories were small in magnitude and did not differ by marital status, consistent with previous studies reporting stable cognition and limited variability in FAQ scores among CN^24,38^, which may reduce the sensitivity to detect social moderators such as marital status. Prior work suggests MCI as the stage where cognitive decline becomes clearly measurable compared to CN^26,39^. In our MCI sample, married participants exhibited greater cognitive decline over time than their unmarried counterparts. Although seemingly counterintuitive given literature identifying marital dissolution as a risk factor for cognitive decline^40–42^, emerging evidence challenges the assumption that being married necessarily confers an advantage. Individuals with low marital quality may have health risks that are similar to or worse than the unmarried^43^. Recent work on marital histories further suggests that complex marital histories are associated with worse cognition^44^, that ending a stressful marriage, in some cases, increases life satisfaction^45^ and happiness^46^, which are associated with better cognition and lower dementia risk^47–50^ .

Additionally, married MCI participants enrolled with the highest FAQ scores and exhibited larger increases over time than divorced and never-married groups. These results extend prior work using the NACC UDS that found married MCI participants to have a higher risk of all-cause dementia than unmarried participants^9^. One possible interpretation is that married MCI participants presented at a later stage of impairment, with greater functional dependence at enrolment and steeper cognitive and functional decline thereafter. Although spousal support may promote general health-seeking behaviour^11^, which could account for the earlier enrolment of married participants with higher cognition, recognition of cognitive symptoms specifically may be delayed. Although spouses often serve as primary observers of cognitive and functional changes, they may initially attribute cognitive lapses to normal ageing or stress, delaying the decision to seek medical advice^51,52^. As difficulties become more pronounced and interfere with daily functioning at MCI, spouses may then notice the decline and initiate healthcare consultations^53,54^. Notably, widowed MCI participants had lower FAQ scores at enrolment but did not differ significantly in their FAQ trajectories from married MCI participants. Spousal loss may reduce instrumental support and reveal greater day-to-day dependence^55,56^. Hence their functional difficulties may be readily observed and reported by their informants. Given the modest size of these effects, these findings should be interpreted cautiously.

Next, we explored how the relationship between functional dependence and cognition varies by diagnostic and marital context. As hypothesised, lower cognition was associated with higher FAQ scores overall, and this association was markedly stage and marital status dependent. At baseline, the negative association was stronger in MCI than in CN; and within MCI it was stronger for married than for unmarried participants.

Our results are consistent with the possibility that functional dependence may be more reported and possibly noticed earlier, in married MCI participants. At MCI and low cognition, where deficits are likely more apparent^57,58^, married participants enrolled with higher FAQ scores than unmarried participants. FAQ scores have been found to be dependent on informant characteristics and context^20,59,60^. Unlike other informants, spouses report more cognitive deficits and more accurately predict cognitive trajectories^18,19^. Spouses also take on more responsibility for IADL as subtle deficits appear, heightening their awareness of change in their partner’s functioning^61,62^. Additionally, marital status is associated with systematic differences in the quantity and type of social relationships in later life^21^. Married older adults often have larger networks of close social ties than unmarried ones^28,29^, which may mean more contacts with regular exposure to their everyday functioning. Strikingly, at high cognition, only divorced participants had lower FAQ scores than married participants. One possibility is that divorced MCI individuals with high cognition have more independent routines and greater self-management after marital dissolution^63,64^. Divorce can also disrupt social networks and leave smaller close-support networks than married individuals have^29,65,66^. Divorced individuals may therefore have fewer informants with exposure to their daily functioning, perceiving them as more independent and under-reporting functional dependence. Alternatively, the lower scores may reflect genuinely better preserved function in this subgroup. Regardless, these explanations remain speculative.

Moreover, we found the negative association between cognition and FAQ scores became steeper over follow-up, particularly in MCI. This may reflect the heterogeneous course of MCI^67^, with some individuals reverting to normal cognition, and others exhibiting further decline, increasing the spread in both cognition and functional ratings, such that the gap in FAQ scores between participants with lower and higher cognition widened over time. Changes in the association between cognition and FAQ scores over time also differed by marital status. Never-married participants had lower baseline FAQ scores and smaller increases in FAQ scores than married participants. The cognition–FAQ association became more negative over time, but to a lesser extent among never-married than married participants. Never-married individuals often develop long-standing self-reliance in managing daily life^68,69^, and such established routines may mask impairments through routines and effort^70^. Hence, their informants may under-report the functional expression of cognitive decline. The marital differences did not vary significantly by clinical group (*P* = .061). However, as this four-way interaction (Time × Marital Status × Cognition × Clinical Group) is difficult to detect statistically and the baseline results suggest that the marital patterns are not identical in CN and MCI participants, the absence of significance should not be taken as evidence that the patterns are the same across clinical groups. Larger samples or more targeted analyses are needed to test this.

As individuals are often unaware of their own symptoms during the initial stages of dementia^71^, informant-rated functional dependence plays a central role in both differential diagnosis and the evaluation of treatment and cognitive outcomes^59^. Worse cognitive and FAQ trajectories among married individuals may reflect later presentation and more reporting of functional dependence. Taken together, these patterns suggest that marriage may may lead to early enrolment to memory clinics, while simultaneously creating conditions in which functional lapses are more reported, extending existing work on the benefits of marriage.

Several limitations should be considered. First, participants were drawn from a volunteer clinic-based cohort in the USA, which may introduce biases such as the overrepresentation of White individuals and preferential enrolment of those with access to specialist services^72^. Second, due to the observational design of this study, differences may reflect genuine differences in functional status, differences in how functional difficulties are observed and reported, or both. Because the FAQ is informant-rated, we cannot separate these explanations. Results may also not extend to different functional assessments^10^. Likewise, a stronger negative association between cognition and FAQ scores does not, by itself, establish that reports are more accurate. Third, although omnibus tests evaluated whether marital status as a whole was associated with each outcome, follow-up contrasts compared each unmarried group only with married participants. This approach followed directly from our hypotheses, which were framed as differences between married and unmarried participants. Further research could explicitly formulate and test hypotheses concerning differences among unmarried groups to clarify whether distinct marital histories are associated with different patterns of outcomes. Fourth, although we framed marital status as a marker of the participant’s broader relational context, it is an indirect proxy. Interpretations that marital differences in FAQ scores reflect differences in how functional difficulties are observed and reported therefore remain inferential. Lastly, other measures, such as marital quality or transitions which may shape both cognitive trajectories and the reporting of functional dependence were not available^73^. Future work using richer measures of marital histories will be important to clarify how marital status may affect how functional and cognitive changes are noticed and acted upon.

To conclude, marital status was associated with cognition and functional dependence ratings differently across clinical groups. Across clinical groups, married participants had higher baseline cognitive scores than unmarried participants. Among CN participants, marriage was not associated with differences in cognitive and functional trajectories. Among MCI participants, married individuals showed greater cognitive decline than other marital status groups and greater increases in functional dependence over time than divorced and never-married participants. Exploratory analyses further indicated that the negative association between cognition and FAQ scores at baseline varied by marital status, particularly in MCI. Together, these findings do not support a uniform cognitive or functional advantage associated with marriage and highlight the importance of considering marital context and clinical stage when interpreting functional and cognitive scores in memory clinic samples, particularly in studies of early detection.

## Data Availability

All data produced are available online at https://www.naccdata.org/

## ACKNOWLEDGEMENTS

The NACC database is funded by NIA/NIH Grant U24 AG072122. NACC data are contributed by the NIA-funded ADRCs: P30 AG062429 (PI James Brewer, MD, PhD), P30 AG066468 (PI Oscar Lopez, MD), P30 AG062421 (PI Teresa Gomez-Isla, MD), P30 AG066509 (PI Thomas Grabowski, MD), P30 AG066514 (PI Mary Sano, PhD), P30 AG066530 (PI Helena Chui, MD, Arthur Toga, PhD), P30 AG066507 (PI Marilyn Albert, PhD), P30 AG066444 (PI David Holtzman, MD), P30 AG066518 (PIs Lisa Silbert, MD, Kevin Duff, PhD), P30 AG066512 (PI Thomas Wisniewski, MD), P30 AG066462 (PI Scott Small, MD), P30 AG072979 (PI David Wolk, MD), P30 AG072972 (PIs Charles DeCarli, MD, Rachel Whitmer, PhD), P30 AG072976 (PI Andrew Saykin, PsyD), P30 AG072975 (PI Julie Schneider, MD, MS), P30 AG072978 (PI Ann McKee, MD), P30 AG072977 (PI Robert Vassar, PhD), P30 AG066519 (PI Joshua Grill, PhD), P30 AG062677 (PIs Brad Boeve, MD, Ronald Petersen, MD, PhD), P30 AG079280 (PI Jessica Langbaum, PhD), P30 AG062422 (PI Gil Rabinovici, MD), P30 AG066511 (PI Allan Levey, MD, PhD), P30 AG072946 (PI Linda Van Eldik, PhD), P30 AG062715 (PI Sanjay Asthana, MD, FRCP), P30 AG072973 (PI Russell Swerdlow, MD), P30 AG066506 (PIs Glenn Smith, PhD, ABPP, David Lowenstein, PhD, Ranjan Duara, MD), P30 AG066508 (PIs Stephen Strittmatter, MD, PhD, Christopher Van Dyck, MD), P30 AG066515 (PI Victor Henderson, MD, MS), P30 AG072947 (PI Suzanne Craft, PhD), P30 AG072931 (PI Henry Paulson, MD, PhD), P30 AG066546 (PIs Sudha Seshadri, MD, Gladys Maestre, MD, PhD), P30 AG086401 (PI Erik Roberson, MD, PhD), P30 AG086404 (PI Gary Rosenberg, MD), P30 AG086403 (PI Angela Jefferson, PhD), P30 AG072958 (PIs Heather Whitson, MD, Gwenn Garden, MD, PhD), P30 AG072959 (PI Jagan Pillai, MD, PhD), P30 AG092752 (Ihab Hajjar, MD, MS). The content is solely the responsibility of the authors and does not necessarily represent the official views of the NIH.

## Consent Statement

Consent was not necessary. Ethics approval and informed consent were obtained locally by each participating Alzheimer’s Disease Research Center in the National Alzheimer’s Coordinating Center

