## Supplementary Material for "Marital Status and Cognitive–Functional Trajectories in Cognitively Normal and Mild Cognitively Impaired Older Adults"

### Table 1. Likelihood Ratio Tests Comparing Nested Linear Mixed-Effects Models of Cognitive Composite Scores

| Model | No. of parameters | AIC | BIC | Log likelihood | −2 Log likelihood | $\chi^2$[a] | df | *P* value |
| --- | --- | --- | --- | --- | --- | --- | --- | --- |
| Model 1: main effects[b] | 13 | 17483 | 17591 | −8728.4 | 17457 | — | — | — |
| Model 2: + time interactions[c] | 20 | 16488 | 16655 | −8224.2 | 16448 | 1008.39 | 7 | <.001 |
| Model 3: + marital × clinical group[d] | 26 | 16454 | 16670 | −8201.1 | 16402 | 46.13 | 6 | <.001 |

NOTE. Abbreviations: AIC, Akaike information criterion; BIC, Bayesian information criterion; CN, cognitively normal; MCI, mild cognitive impairment.

[a]Likelihood ratio test comparing each model with the preceding model. All models were fitted using maximum likelihood and included participant-level random intercepts and random slopes for time.

[b]Time, marital status, clinical group (CN vs MCI), sex, years of education, and age.

[c]Adds the interaction of time with marital status, clinical group, sex, years of education, and age.

[d]Adds the marital status × clinical group and marital status × clinical group × time interactions.

**Table 2. Adjusted Baseline Cognitive Composite Scores and Rates of Change by Clinical group and Marital Status**

| | Baseline cognitive composite, adjusted mean (95% CI)[a] | Rate of change, estimate (95% CI)[b] | *P* value[c] |
|---|---|---|---|
| **Cognitively normal** | | | |
| Overall[d] | 0.167 [0.151, 0.183] | 0.0121 [0.0082, 0.0160] | <.001 |
| *Marital status* | | | |
| Married | 0.211 [0.196, 0.225] | 0.0105 [0.0070, 0.0140] | <.001 |
| Widowed | 0.160 [0.133, 0.186] | 0.0154 [0.0089, 0.0219] | <.001 |
| Divorced | 0.157 [0.133, 0.182] | 0.0129 [0.0066, 0.0191] | <.001 |
| Never married | 0.141 [0.101, 0.180] | 0.0098 [−0.0001, 0.0196] | .052 |
| **Mild cognitive impairment** | | | |
| Overall[d] | −0.344 [−0.366, −0.323] | −0.0329 [−0.0390, −0.0268] | <.001 |
| *Marital status* | | | |
| Married | −0.330 [−0.347, −0.314] | −0.0547 [−0.0592, −0.0501] | <.001 |
| Widowed | −0.344 [−0.381, −0.306] | −0.0276 [−0.0383, −0.0169] | <.001 |
| Divorced | −0.335 [−0.368, −0.302] | −0.0312 [−0.0408, −0.0215] | <.001 |
| Never married | −0.368 [−0.428, −0.309] | −0.0182 [−0.0356, −0.0008] | .04 |

NOTE. Estimates were derived from the full linear mixed-effects model (Model 3) using estimated marginal means, averaged over sex and with years of education and age held at their sample means. Higher cognitive composite scores indicate better cognition. The model included participant-level random intercepts and random slopes for time and was fitted by maximum likelihood; df were approximated using the Satterthwaite method.

[a]Estimated marginal mean at baseline (time = 0).

[b]Estimated change in cognitive composite score in years since baseline.

[c]Test of whether the rate of change differs from 0.

[d]Averaged with equal weight across the 4 marital status categories.

**Table 3. Likelihood Ratio Tests Comparing Nested Linear Mixed-Effects Models of FAQ Scores**

| Model | No. of parameters | AIC | BIC | Log likelihood | −2 Log likelihood | $\chi^2$[a] | df | *P* value |
|---|---|---|---|---|---|---|---|---|
| Model 1: main effects[b] | 13 | 149489 | 149597 | −74731 | 149463 | — | — | — |
| Model 2: + time interactions[c] | 20 | 148222 | 148388 | −74091 | 148182 | 1280.98 | 7 | <.001 |
| Model 3: + marital × clinical group[d] | 26 | 148085 | 148301 | −74017 | 148033 | 148.56 | 6 | <.001 |

NOTE. Abbreviations: AIC, Akaike information criterion; BIC, Bayesian information criterion; CN, cognitively normal; MCI, mild cognitive impairment.

[a]Likelihood ratio test comparing each model with the preceding model. All models were fitted using maximum likelihood and included participant-level random intercepts and random slopes for time.

[b]Time, marital status, clinical group (CN vs MCI), sex, years of education, and age.

[c]Adds the interaction of time with marital status, clinical group, sex, years of education, and age.

[d]Adds the marital status × clinical group and marital status × clinical group × time interactions.

### Table 4. Adjusted Baseline FAQ Scores and Rates of Change by Clinical group and Marital Status

| | Baseline FAQ score, adjusted mean (95% CI)[a] | Rate of change, estimate (95% CI)[b] | *P* value[c] |
|---|---|---|---|
| **Cognitively normal** | | | |
| Overall[d] | 0.24 [0.13, 0.34] | 0.08 [0.04, 0.13] | .002 |
| *Marital status* | | | |
| Married | 0.20 [0.10, 0.29] | 0.10 [0.06, 0.14] | <.001 |
| Widowed | 0.28 [0.08, 0.47] | 0.05 [−0.02, 0.12] | .13 |
| Divorced | 0.24 [0.07, 0.41] | 0.091 [0.02, 0.16] | .01 |
| Never married | 0.24 [−0.03, 0.51] | 0.086 [−0.03, 0.20] | .13 |
| **Mild cognitive impairment** | | | |
| Overall[d] | 3.21 [3.07, 3.35] | 0.87 [0.80, 0.94] | <.001 |
| *Marital status* | | | |
| Married | 3.99 [3.88, 4.09] | 1.13 [1.08, 1.19] | <.001 |
| Widowed | 3.60 [3.32, 3.87] | 1.05 [0.93, 1.16] | <.001 |
| Divorced | 2.68 [2.45, 2.92] | 0.80 [0.70, 0.91] | <.001 |
| Never married | 2.58 [2.18, 2.99] | 0.51 [0.31, 0.71] | <.001 |

NOTE. Estimates were derived from the full linear mixed-effects model (Model 3) using estimated marginal means, averaged over sex and with years of education and age held at their sample means. Higher Functional Activities Questionnaire (FAQ) scores indicate greater functional impairment. The model included participant-level random intercepts and random slopes for time and was fitted by maximum likelihood; df were approximated using the Satterthwaite method.

[a]Estimated marginal mean at baseline (time = 0).

[b]Estimated change in FAQ score (points) in years since baseline.

[c]Test of whether the rate of change differs from 0.

[d]Averaged with equal weight across the 4 marital status categories.
